# Hospital-Level Generalisability of ICU Delirium Prediction: Retrospective External Validation Study

**DOI:** 10.64898/2026.12.07.26369892

**Authors:** Santhakumar Ramamoorthy, Glenn Matthews, Shaun L. Cloherty, Mahdi Babaei, James Mahon, Richard Kane, Christine Untario, David A. Scott, Lis Evered, Priya Rani

## Abstract

**Background:** Intensive care unit (ICU) delirium prediction models may perform differently when applied to other hospitals. External evaluation needs to consider the accuracy of predicted risks, alert workload, and delirium assessment practices alongside discrimination.

**Objective:** To evaluate the hospital-level generalisability of a fixed-time ICU delirium prediction model, including discrimination, calibration, and alert performance, and to explore adaptation using limited local data.

**Methods:** This retrospective study generated one prediction at ICU hour 24 for a first documented positive Confusion Assessment Method for the ICU (CAM-ICU) result during the next 24 hours. Eligible stays had no documented positive result before prediction and at least one valid assessment during the prediction horizon. Logistic regression, gradient boosting, and a bidirectional long short-term memory network were developed using the Medical Information Mart for Intensive Care IV (MIMIC-IV) and evaluated without updating in the eICU Collaborative Research Database (eICU-CRD), using 17 shared clinical variables. Evaluation covered discrimination, calibration, and hospital variation. Exploratory analyses examined alert policies, CAM-ICU assessment coverage, and local updating, separately from frozen external validation.

**Results:** The primary cohorts included 31,020 MIMIC-IV stays with 3,444 delirium events and 10,495 eICU-CRD stays with 746 delirium events across 44 hospitals. Gradient boosting achieved an internal area under the receiver operating characteristic curve (AUROC) of 0.848 (95% CI 0.834-0.864) and an external AUROC of 0.744 (95% CI 0.724-0.764). External risks were overestimated; the calibration slope increased from 0.64 to 0.93 after recalibration. Among 13 hospitals with at least 20 delirium events, the 95% AUROC prediction interval was 0.60-0.85. Glasgow Coma Scale (GCS) measures contributed strongly to prediction. At equal 10% alert workload, sensitivity was 34.7% for the full model and 31.8% for an age-and-GCS baseline. A frozen threshold selected to flag 10% of stays in MIMIC-IV produced hospital alert rates of 4.9%-14.5% and sensitivities of 12%-40% externally. Local updating with 100-200 stays reduced median calibration error, but some updates increased error.

**Conclusions:** The model retained predictive ability in external validation, although discrimination, calibration, and alert performance varied across hospitals. Updating the model using local data improved risk estimates on average, but the benefits were inconsistent. Hospitals should test the model’s performance and adjust its risk estimates as needed before practical use. These findings apply to patients with a recorded CAM-ICU assessment during the prediction window.

## Introduction

Delirium is an acute disturbance of attention and cognition that is common among critically ill adults and is associated with increased mortality and long-term cognitive decline [1-3]. A systematic review and meta-analysis involving 27,342 patients reported a pooled delirium prevalence of 31% (95% CI 24-41%) among intensive care unit (ICU) patients, with substantial variation across study populations and assessment practices [4]. The development of delirium is multifactorial, involving predisposing factors such as advanced age and pre-existing cognitive impairment, alongside precipitating factors including acute physiological disturbances, mechanical ventilation, and sedative exposure [5,6]. Multicomponent non-pharmacological interventions targeting modifiable risk factors, including sleep disruption, immobility, and sensory impairment, are recommended for critically ill adults [7]. These findings highlight the potential clinical value of identifying patients at elevated risk before delirium is documented.

Several prediction models have been developed to estimate delirium risk in ICU patients, including the multicentre PRE-DELIRIC model [8,9] and the admission-based E-PRE-DELIRIC model [10]. Systematic reviews have highlighted considerable variation in model development, reporting quality, external validation, and risk of bias [11]. More recent machine learning approaches have demonstrated promising discrimination in internal validation [12,13], but their performance across independent healthcare settings remains uncertain. Studies using the Medical Information Mart for Intensive Care IV (MIMIC-IV) and the eICU Collaborative Research Database (eICU-CRD) have reported external predictive performance, including Li et al [14] and DeLLiriuM [15]. However, differences in study populations, outcome definitions, predictor harmonisation, and the handling of patients without documented delirium assessments limit direct comparisons.

External validation requires evaluation of both discrimination and calibration in independent settings [16-18]. Differences in patient characteristics, clinical documentation, and measurement practices can affect model performance across settings [16,17,19]. In ICU delirium prediction, outcomes are commonly identified using validated instruments such as the Confusion Assessment Method for the Intensive Care Unit (CAM-ICU) [20]. Routine CAM-ICU use has shown lower sensitivity than that reported in research assessments [21]. Outcome ascertainment also depends on whether and when assessments are performed. This makes assessment practices relevant to the population represented in a validation cohort. Evaluating hospital-level performance, alert workload, and the stability of local adaptation can therefore provide information beyond overall external discrimination [22]. The intended use is to flag patients at higher predicted risk for clinical review and delirium assessment, alongside routine screening. Alerts were evaluated retrospectively.

The objectives of this study were: (1) to develop and evaluate the robustness of a fixed-time prediction model for incident delirium in ICU patients; (2) to assess the generalisability of model performance across hospitals; (3) to evaluate clinical and operational reliability, including alert performance and the influence of delirium assessment practices; and (4) to investigate the feasibility and stability of hospital-specific model adaptation using limited local data.

This study investigated the hospital-level generalisability of a fixed-time ICU delirium prediction model developed using MIMIC-IV and externally validated using eICU-CRD. Model performance was evaluated across hospitals. Exploratory analyses examined alerts, CAM-ICU assessment practices, and model updating using local data. The prediction task was defined as a single risk estimate generated at ICU hour 24 for the first documented positive CAM-ICU assessment during the subsequent 24 hours, rather than continuous delirium monitoring.

## Methods

### Ethical Considerations

This retrospective study used deidentified data from MIMIC-IV version 3.1 [23,24] and eICU-CRD version 2.0 [25]. The collection of patient information and creation of the MIMIC-IV research resource were reviewed by the institutional review board of Beth Israel Deaconess Medical Center, which approved data sharing and waived informed consent [23,24]. Both databases provide data deidentified in accordance with the privacy requirements of the Health Insurance Portability and Accountability Act (HIPAA). Separate institutional review board approval was not required for this secondary analysis of deidentified data, which involved no direct participant contact.

The authors completed the required coursework and human subjects protection training through the Massachusetts Institute of Technology Affiliates programme (record ID 62569697) to obtain credentialed access to the databases. Data access and use were subject to the relevant data-use agreements. The study was reported in accordance with the TRIPOD+AI reporting guideline [26] (Checklist 1).

### Study Design and Data Sources

This retrospective multicentre study used MIMIC-IV (version 3.1) [23,24] and eICU-CRD (version 2.0) [25]. MIMIC-IV contains deidentified electronic health records from adult ICU admissions at a single academic medical centre in Boston, United States, between 2008 and 2022. The eICU-CRD contains data from more than 200,000 ICU admissions across 208 hospitals in the United States between 2014 and 2015.

MIMIC-IV was used for model development and internal validation, whereas eICU-CRD served as an independent external validation cohort to evaluate model generalisability across hospitals. A fixed-time prediction framework was used to estimate the risk of a first documented positive CAM-ICU result within 24 hours following ICU hour 24. Models developed using MIMIC-IV were initially evaluated in eICU-CRD without refitting or recalibration. Additional analyses examined differences in discrimination and calibration between hospitals, alert performance, and delirium assessment practices. Model adaptation using small samples of local data was also evaluated. Model updating and analyses using external outcome information were kept separate from the primary external validation.

### Study Population and Cohort Selection

The study population comprised adult ICU stays meeting the eligibility criteria at ICU hour 24. Eligible stays required the patient to remain in the ICU at that time, have no advanced dementia, have no documented positive CAM-ICU result before hour 24, and have vital-sign data available before the prediction time. Inclusion in the primary analysis additionally required at least one valid CAM-ICU assessment during the subsequent 24-hour prediction horizon; assessments recorded as unable to assess were not considered valid. Stays without an assessment in the prediction horizon were excluded from the primary analysis and evaluated separately in a sensitivity analysis. All adult ICU stays in MIMIC-IV were screened. The eICU-CRD extraction included stays lasting at least 24 hours, with at least one valid CAM-ICU assessment during the ICU stay and no recorded dementia history or diagnosis. The eligibility criteria described above were then applied to both databases, including a valid CAM-ICU assessment during ICU hours 24-47. Figure 1 shows the cohort selection process.

**Figure 1.**
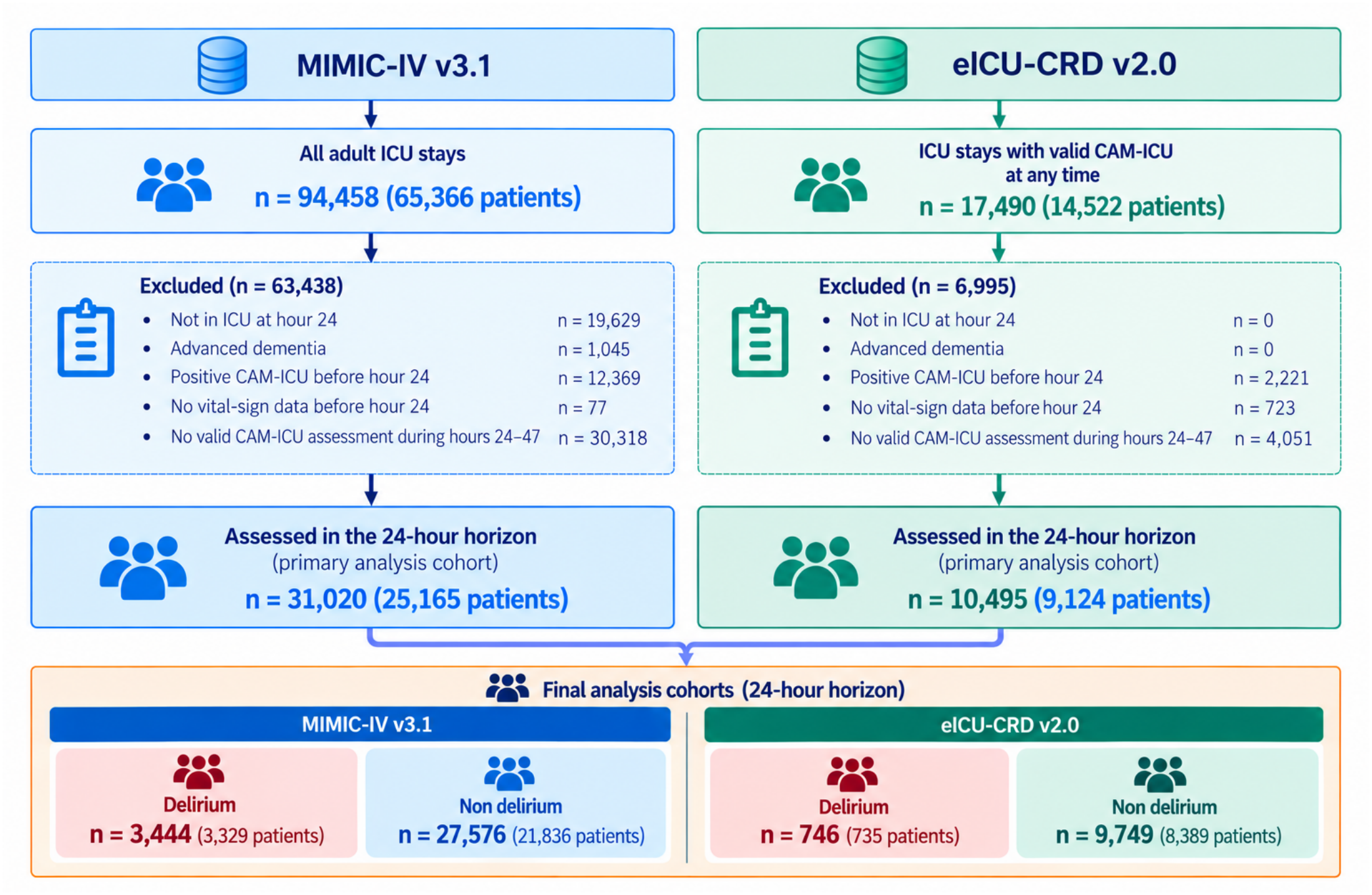
Cohort selection and final analysis cohorts for the primary prediction time (ICU hour 24, 24-hour horizon). Counts are ICU stays, with patient counts in parentheses where specified. The eICU-CRD sampling frame includes only stays with a valid CAM-ICU assessment at any time. Delirium and nondelirium groups denote stays with and without a documented positive CAM-ICU result in the prediction horizon, respectively. CAM-ICU: Confusion Assessment Method for the ICU.

### Prediction Task and Outcome Definition

At ICU hour 24, one prediction was made for each stay to estimate the risk of a first recorded positive CAM-ICU result over the next 24 hours. The outcome was a recorded positive CAM-ICU result. In MIMIC-IV, CAM-ICU results were obtained from the charted delirium assessment, recorded as positive, negative, or unable to assess. In eICU-CRD, results were obtained from the derived CAM-ICU scoring table, with scores of 1 and 0 indicating positive and negative assessments, respectively.

An ICU stay was classified as positive if at least one valid CAM-ICU assessment in the prediction horizon was positive.

If multiple assessments were positive, the first positive result defined the delirium event time. A stay was classified as negative if at least one valid assessment was available and all valid assessments were negative. Assessments recorded as unable to assess were not treated as negative results. Stays with no valid assessment in the prediction horizon were excluded from the primary analysis. Sensitivity analyses evaluated three additional prediction-time and horizon combinations: ICU hour 24 with a 48-hour horizon, ICU hour 48 with a 24-hour horizon, and ICU hour 48 with a 48-hour horizon.

### Predictor Variables and Data Preprocessing

Predictor variables were selected according to their availability in both databases. A variable was retained if at least one value was recorded during ICU hours 0 to 23 in at least 70% of stays in each database. Seventeen variables met this criterion: heart rate, respiratory rate, oxygen saturation, temperature, systolic blood pressure, diastolic blood pressure, mean blood pressure, total Glasgow Coma Scale (GCS) score and its eye, verbal, and motor components, glucose, urine output, white cell count, platelets, blood urea nitrogen, and creatinine. Sodium, lactate, and bilirubin were excluded because their coverage was below the threshold in eICU-CRD.

For each retained variable, six summary features were calculated: the last value, mean, minimum, maximum, and standard deviation during ICU hours 0 to 23, and the mean during the final 6 hours of that window. Eight static predictors were included: age, sex, exposure to sedatives, opioids, vasoactive agents, neuromuscular blockers, and antibiotics from ICU admission to the prediction time, and invasive ventilation during the first 24 hours. Medication exposure indicated any recorded use before ICU hour 24. Invasive ventilation was recorded as present or absent during the first 24 hours. The tabular models therefore used 110 features, comprising 102 summary features and 8 static predictors. Only information available before the prediction time was used; hospital identifiers, ICU length of stay, and charting-count features were excluded from the primary models. Richmond Agitation-Sedation Scale (RASS) values, which are charted together with CAM-ICU assessments, were included only in a sensitivity analysis.

Missing data were handled separately for each model. Logistic regression used median imputation with missingness indicators, whereas histogram-based gradient boosting used its native handling of missing values without imputation. For the sequence model, values were carried forward within each ICU stay, with an indicator recording whether each variable was observed in each hour. Standardization statistics were obtained from the MIMIC-IV training split.

### Model Development and Internal Validation

Model development and internal validation were performed using MIMIC-IV. ICU stays were split by patient into training (70%), validation (10%), and test (20%) sets, so that stays from the same patient were assigned to a single set. Hyperparameters were selected using 5-fold patient-grouped cross-validation within the training set, with three candidate settings evaluated for each model. No class rebalancing was used.

Three models were developed using the same MIMIC-IV data partitions: L2-penalized logistic regression with median imputation and missingness indicators, histogram-based gradient boosting [27], and a bidirectional long short-term memory (LSTM) network [28,29]. The logistic regression and gradient boosting models used the tabular predictors described in the preceding subsection. The LSTM network used standardized hourly measurements from the first 24 hours of each ICU stay. Static predictors were concatenated before the output layer.

The LSTM network used 64 hidden units per direction, mean and maximum pooling, a dropout rate of 0.3, and the AdamW optimizer. Early stopping was based on validation-set area under the receiver operating characteristic curve (AUROC). The LSTM was trained with three random seeds, and its predictions were averaged.

### External Validation and Hospital-Level Analysis

The frozen MIMIC-IV models were applied to all stays in the primary eICU-CRD cohort without refitting or recalibration [18]. Overall performance was evaluated using AUROC, area under the precision-recall curve (AUPRC) [30], Brier score, calibration slope, calibration-in-the-large, and expected calibration error [17]. Recalibration was evaluated separately using two approaches: updating the intercept alone and updating both the intercept and slope. Parameters were estimated using 5-fold cross-fitting grouped by hospital. Each hospital was evaluated using parameters estimated without its own outcome data.

Overall performance included all hospitals. Individual hospital AUROCs and the pooled hospital analysis were limited to the 13 hospitals with at least 20 delirium events. A separate leave-one-hospital-out analysis trained the model using MIMIC-IV and all other eICU-CRD hospitals, then tested it in the excluded hospital. This analysis used the hyperparameters selected in MIMIC-IV. Hospital-specific AUROCs were pooled on the logit scale using a DerSimonian-Laird random-effects model [31]. Between-hospital variation was quantified using I^2^ and a 95% prediction interval for AUROC in a new hospital [32]. The overall AUROC summarized performance across all stays; the pooled AUROC summarized discrimination across the 13 eligible hospitals.

### Statistical Analysis

Cohort comparisons examined missing data, CAM-ICU assessment frequency, and time to the first documented positive CAM-ICU result. Predictor differences were summarized using standardized mean differences, and database separability was evaluated using a gradient boosting classifier and AUROC. Confidence intervals were estimated using bootstrap resampling. Net benefit was evaluated using decision curve analysis [33], and Shapley additive explanations (SHAP) were used to assess variable importance and the direction of model contributions [34,35]. Sensitivity analyses examined alternative prediction times and horizons, feature sets, outcome definitions, assessment patterns, and hospital eligibility thresholds. Analyses were performed in Python using scikit-learn, PyTorch, SHAP, pandas, and SciPy. Additional sensitivity results are provided in Multimedia Appendix 1.

### Exploratory Analyses

These analyses were added after the primary results were known and were interpreted as exploratory. Additional exploratory tables and figures, with essential methods notes, are provided in Multimedia Appendix 2.

### Alert Policies and Hospital-Level Alert Reliability

Alert performance was examined to determine how many stays would be flagged for review and how many subsequent documented delirium events would be identified across hospitals. Alert policies are defined in Table 1. Performance was assessed using sensitivity, positive predictive value, alerts per delirium event, and time to the first documented positive CAM-ICU result. Hospital-level reliability of the frozen 10% policy was evaluated in hospitals with at least 20 delirium events. The full model was compared with an age-and-GCS logistic regression baseline at equal alert workload using bootstrap comparisons.

**Table 1.** Alert policies, threshold selection, and use of local information.

| **Policy** | **Threshold selection** | **Local information** | **Purpose** |
|---|---|---|---|
| Frozen sensitivity target | MIMIC-IV validation set; separate thresholds targeting 70% and 80% sensitivity | None for threshold selection | External alert rate and sensitivity |
| Frozen 10% alert rate | MIMIC-IV validation set; 10% alerted | None for threshold selection | Hospital-level alert reliability |
| Workload-matched ranking | Top 5%, 10%, or 20% within each database or hospital | Local risk ranking | Compare models at equal workload |

### Delirium Assessment Practice and Between-Hospital Variation

Differences in CAM-ICU assessment practices were examined in relation to recorded delirium rates and model performance across hospitals. Hospital-level CAM-ICU assessment coverage and frequency during ICU hours 24-47 were examined in hospitals with at least 30 assessed stays. Measures were the percentage of all eligible stays assessed, including stays with no recorded assessment, and the number of assessments per assessed stay. Associations with observed prevalence, observed/expected delirium events, and AUROC were evaluated using Spearman correlations. Weighted regression in hospitals with at least 50 assessed stays and one delirium event examined the association between coverage and prevalence after adjustment for mean predicted risk. Minimum sample thresholds were used to reduce instability in estimates from hospitals with few assessed stays. A sensitivity analysis was restricted to stays assessed at least once during the ICU admission.

### Database Audit, Selection, and Hierarchical Analyses

Additional analyses examined the influence of data recording and cohort selection on model performance, together with differences in calibration across hospitals. Recording patterns were compared between databases, and the model was refitted after harmonizing measurement precision. Selection analyses examined differences between stays with and without a CAM-ICU assessment during the prediction horizon. These analyses used cross-fitted assessment-probability models, inverse-probability weighting, and AUROC stratified by pre-prediction RASS, ventilation, and verbal GCS. Hierarchical logistic models with partial pooling across all 44 hospitals estimated hospital-level calibration differences and calibration prediction intervals for a new hospital. This analysis examined whether predicted delirium risks were too high or too low across hospitals, drawing on information from other hospitals to improve estimates in smaller hospitals.

### Local Adaptation

Local model updating was evaluated to determine whether small samples of hospital data could improve the accuracy of predicted delirium risks. Local adaptation used samples of 25, 50, 100, and 200 stays from hospitals with at least 20 delirium events. Local intercept updating and intercept-and-slope updating were compared with the frozen model [36]. An intercept adjustment estimated from other hospitals was evaluated alone and as a prior for local intercept updating, excluding the hospital being adapted when estimating the adjustment. Updated models were tested on stays outside the adaptation sample. Penalized estimation retained samples with no delirium events. Performance was assessed using absolute calibration-in-the-large error, Brier score, and calibration error among stays with updated risk of at least 20%.

## Results

### Cohorts

Figure 1 shows the cohort flow. In MIMIC-IV, 94,458 adult ICU stays yielded 61,338 eligible stays at hour 24; 31,020 (50.6%) had at least one valid CAM-ICU result in the next 24 hours, and 3,444 of these (11.1%) had a positive result. In eICU-CRD, the extracted cohort included 17,490 stays from 51 hospitals. Of these, 14,546 met the eligibility criteria, and 10,495 (72.2%) had a valid CAM-ICU assessment during the prediction window. These stays came from 44 hospitals and included 746 (7.1%) with a positive result. Patients with a delirium event were older (MIMIC-IV median 69 vs 66 years), had longer ICU stays, higher hospital mortality (19.5% vs 6.2% in MIMIC-IV; 16.5% vs 5.3% in eICU-CRD), lower GCS, and more ventilation and sedation (Table 2).

**Table 2.** Characteristics of the primary cohorts by outcome. Values are median [IQR] or percentage.

| **Characteristic** | **MIMIC-IV<br>no delirium event** | **MIMIC-IV<br>delirium event** | **eICU-CRD<br>no delirium event** | **eICU-CRD<br>delirium event** |
|---|---|---|---|---|
| Stays, n (delirium events) | 27,576 | 3,444 | 9,749 | 746 |
| Age, years, median [IQR] | 66.0 [55.0-76.0] | 69.0 [58.0-79.0] | 65.0 [53.0-76.0] | 65.5 [54.0-77.0] |
| Male sex | 56.4% | 56.9% | 52.3% | 57.4% |
| ICU length of stay, hours | 62.0 [44.8-98.2] | 118.7 [74.2-212.0] | 61.1 [44.1-93.7] | 95.2 [55.8-160.5] |
| In-hospital death | 6.2% | 19.5% | 5.3% | 16.5% |
| Ventilated in first 24 h | 24.9% | 53.7% | 20.2% | 36.9% |
| Sedative exposure | 30.0% | 56.9% | 24.2% | 45.4% |
| Opioid exposure | 36.2% | 53.5% | 36.4% | 44.8% |
| Vasoactive exposure | 27.3% | 42.4% | 18.9% | 29.5% |
| Antibiotic exposure | 53.6% | 67.9% | 41.3% | 50.0% |
| GCS, last value before prediction time | 15.0 [15.0-15.0] | 10.0 [7.0-14.0] | 15.0 [15.0-15.0] | 14.0 [10.0-15.0] |
| GCS verbal, last value | 5.0 [5.0-5.0] | 1.0 [1.0-5.0] | 5.0 [5.0-5.0] | 4.0 [1.0-5.0] |
| Heart rate, last | 82.0 [71.0-95.0] | 85.0 [72.0-98.0] | 83.0 [71.0-96.0] | 87.0 [74.0-101.0] |
| Mean blood pressure, last | 77.0 [69.0-88.0] | 76.0 [68.0-86.0] | 80.0 [71.0-92.0] | 80.0 [70.6-90.0] |
| Urine output, last hourly, mL | 150.0 [60.0-300.0] | 80.0 [40.0-180.0] | 250.0 [100.0-475.0] | 150.0 [50.0-341.8] |
| Platelets, last | 188.0 [137.0-250.0] | 173.0 [118.0-244.8] | 191.0 [140.0-251.0] | 178.0 [129.0-248.0] |
| Creatinine, last, mg/dL | 0.9 [0.7-1.4] | 1.1 [0.8-1.9] | 1.0 [0.7-1.6] | 1.1 [0.7-1.9] |

IQR: interquartile range; GCS: Glasgow Coma Scale. Delirium event: positive CAM-ICU in hours 24 to 47. Hospital mortality is shown as a descriptor of the cohort, not as a predictor.

### Discrimination and Calibration

Gradient boosting had an AUROC of 0.848 (95% CI 0.834-0.864) in the MIMIC-IV test split and 0.744 (95% CI 0.724-0.764) in eICU-CRD. Internal and external AUROCs were 0.833 and 0.684 for logistic regression, and 0.846 and 0.741 for the bidirectional LSTM (Table 3). External AUROCs for individual LSTM seeds ranged from 0.735 to 0.743. The AUPRC of gradient boosting was 0.430 internally and 0.196 externally, with delirium event prevalence of 10.3% and 7.1%, respectively. Figure 2 shows the receiver operating characteristic curves.

**Table 3.** Discrimination and calibration of the three models, internal (MIMIC-IV test) and external (eICU-CRD, frozen) validation. Primary configuration.

| **Model** | **Internal AUROC (95% CI)** | **AUPRC** | **Brier** | **Slope** | **External AUROC (95% CI)** | **AUPRC** | **Brier** | **Slope** |
|---|---|---|---|---|---|---|---|---|
| Logistic regression | 0.833 (0.817-0.849) | 0.401 | 0.076 | 1.00 | 0.684 (0.663-0.706) | 0.174 | 0.067 | 0.30 |
| Gradient boosting | 0.848 (0.834-0.864) | 0.430 | 0.073 | 1.00 | 0.744 (0.724-0.764) | 0.196 | 0.067 | 0.64 |
| BiLSTM (3 seeds) | 0.846 (0.829-0.861) | 0.438 | 0.073 | 0.90 | 0.741 (0.725-0.759) | 0.181 | 0.074 | 0.56 |

AUROC: area under the receiver operating characteristic curve; AUPRC: area under the precision-recall curve; Slope: calibration slope. Delirium event prevalence was 10.3% internally and 7.1% externally.

**Figure 2.**
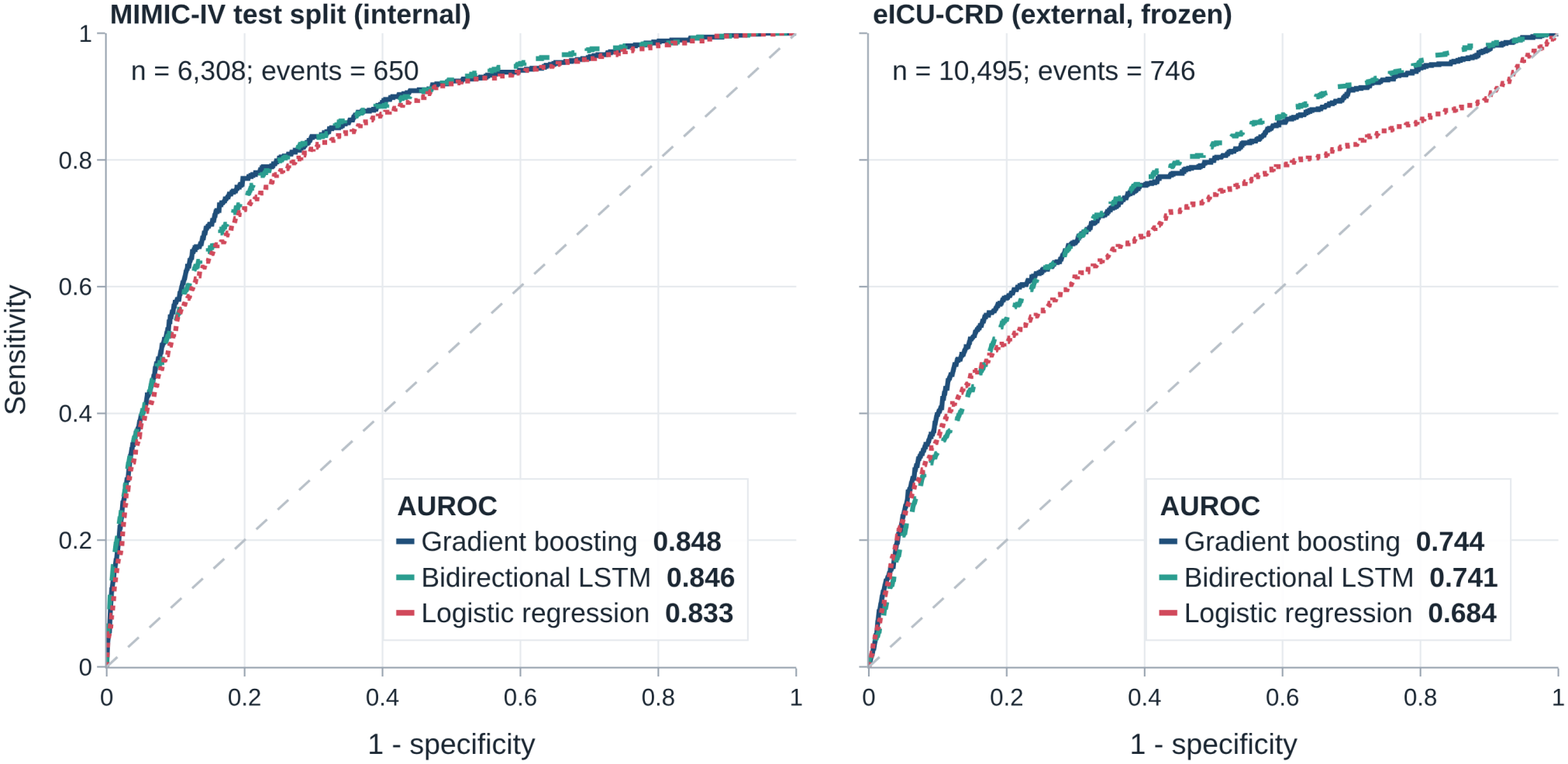
Receiver operating characteristic curves of gradient boosting, the bidirectional LSTM, and logistic regression in the MIMIC-IV test split (left) and in eICU-CRD under frozen external validation (right). The legends give the AUROC of each model.

The gradient boosting calibration slope was 1.00 internally and 0.64 externally. External predictions overestimated delirium risk, with an observed-to-expected ratio of 0.75 (746 observed delirium events compared with approximately 994 expected). Recalibration used eICU-CRD outcomes and was evaluated separately from frozen validation. Intercept-and-slope recalibration increased the calibration slope to 0.93 and reduced expected calibration error from 0.034 to 0.010 (Table 4; Figure 3). Pooled cross-fitted AUROCs were 0.734 after intercept-only recalibration and 0.728 after intercept-and-slope recalibration, compared with 0.744 for the frozen model. These differences reflect changes in ranking across folds with different recalibration parameters; rankings within each fold were unchanged. A single global monotonic recalibration preserves the AUROC at 0.744. Decision curve analysis in eICU-CRD showed net benefit relative to treating all patients and treating none at thresholds of approximately 7%-22%. At higher thresholds, net benefit was approximately zero for the recalibrated model and negative for the frozen model (Figure 3).

**Table 4.**
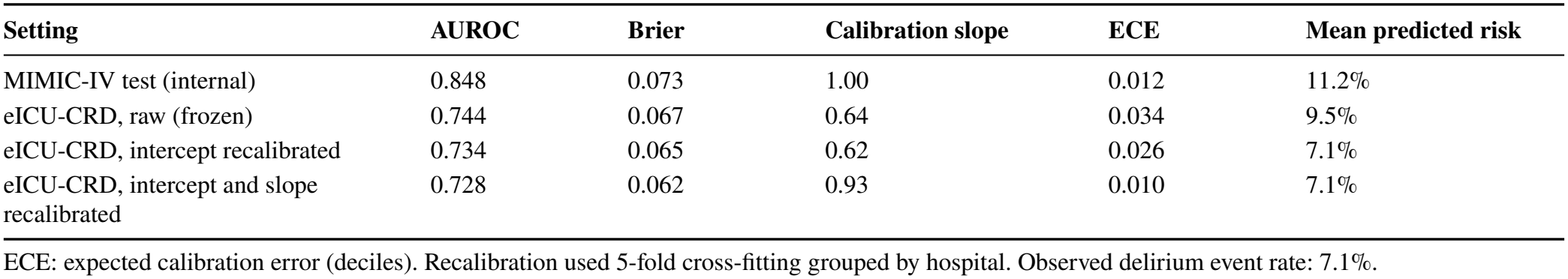
Effect of recalibration on external performance of gradient boosting (eICU-CRD, n=10,495, 746 delirium events).

**Figure 3.**
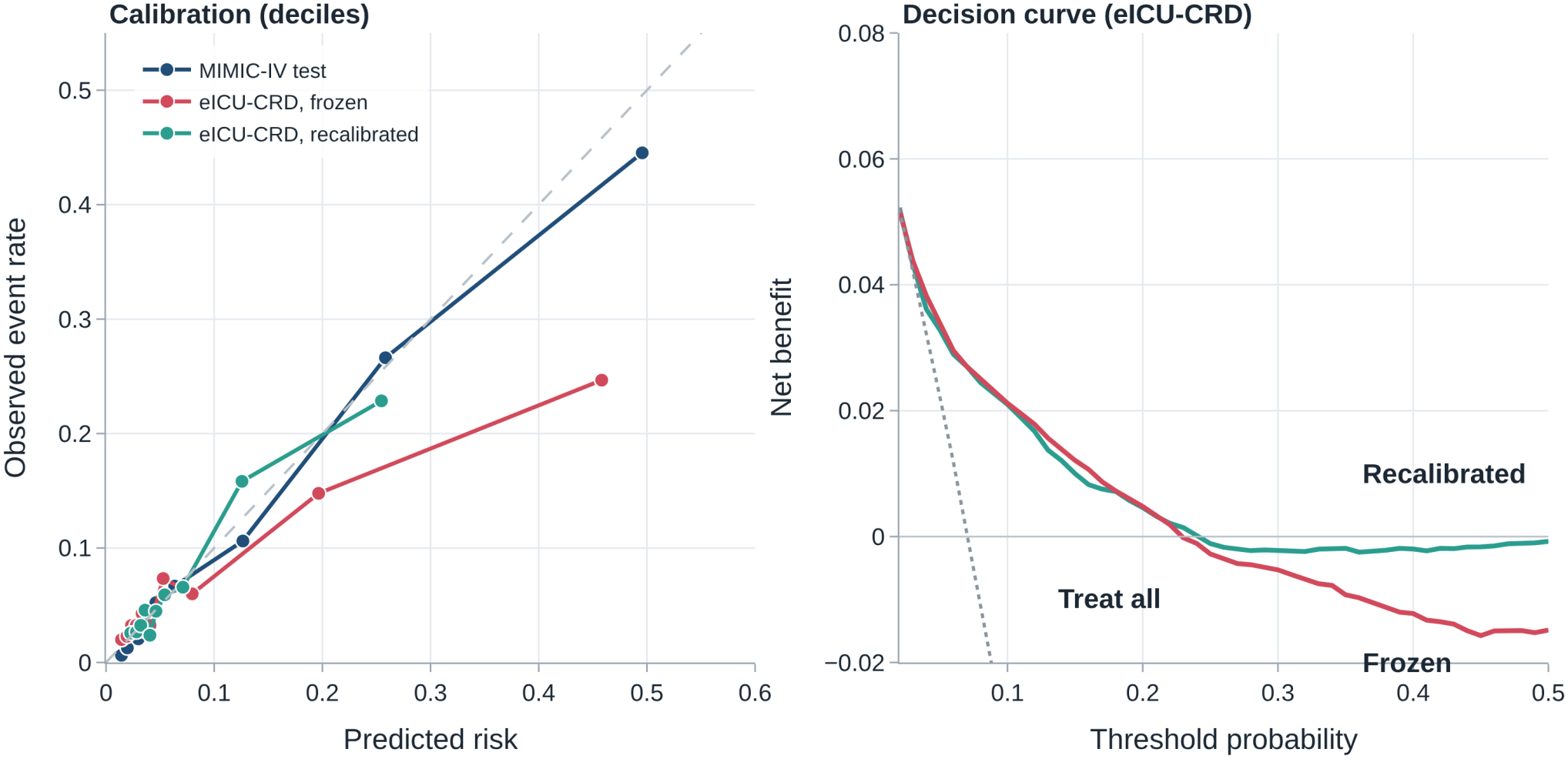
Calibration curves (left) and decision curve in eICU-CRD (right) for gradient boosting.

### Between-Hospital Heterogeneity

Across the 13 hospitals with at least 20 delirium events, AUROCs for the frozen model ranged from 0.64 to 0.87 (Figure 4). The two largest hospitals had AUROCs of 0.801 (hospital 264; 204 delirium events; 95% CI 0.764-0.834) and 0.797 (hospital 243; 68 delirium events; 95% CI 0.741-0.851). The random-effects pooled AUROC was 0.744 (95% CI 0.704-0.780), with I^2^ of 59% and a 95% prediction interval of 0.60-0.85.

**Figure 4.**
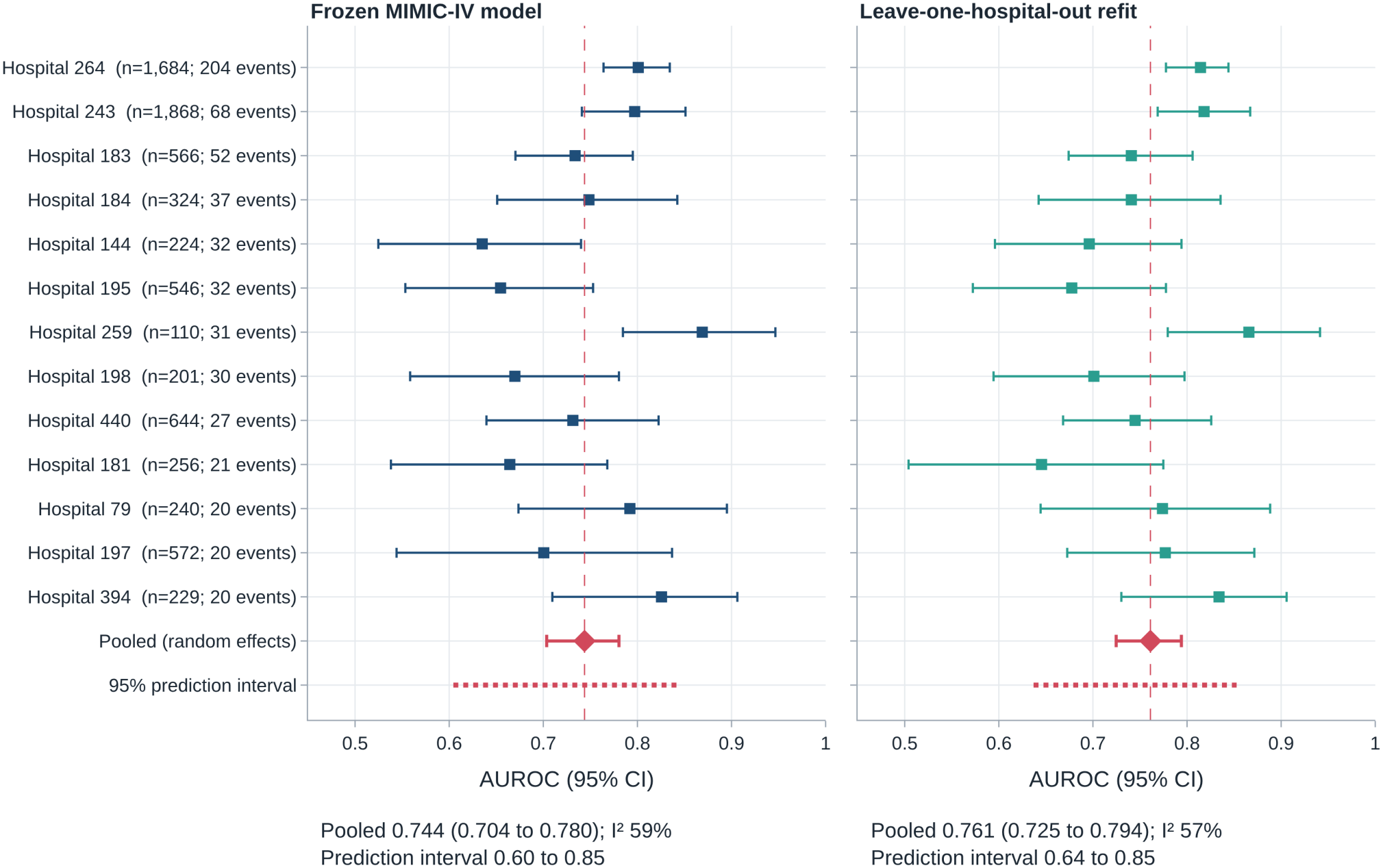
Hospital-level AUROC for the frozen MIMIC-IV model (hospital-stratified external validation, left) and for leave-one-hospital-out refitting with pooled training (right), with random-effects pooled estimates and prediction intervals for AUROC (discrimination), not for calibration. 13 eICU-CRD hospitals with at least 20 delirium events.

Leave-one-hospital-out refitting using MIMIC-IV and the other eICU-CRD hospitals yielded a pooled AUROC of 0.761 (95% CI 0.725-0.794), with I^2^ of 57% and a prediction interval of 0.64-0.85. Sensitivity analyses included hospitals with lower delirium event counts. With a minimum of 10 delirium events, 17 hospitals were included, and the frozen-model pooled AUROC was 0.745 (95% CI 0.705-0.782; prediction interval 0.59-0.86). Including hospitals with fewer delirium events produced similar pooled discrimination but wider prediction intervals.

### Predictor Contributions and Feature Comparisons

Verbal GCS had the highest SHAP importance, followed by total GCS, platelets, GCS eye opening, urine output, age, oxygen saturation, and heart rate (Figure 5). Lower verbal GCS scores at the last assessment before prediction contributed approximately 1-1.5 log-odds toward higher predicted risk, while higher values contributed toward lower risk (Figure 6). Lower mean verbal and total GCS, older age, lower urine output, lower eye-opening and motor scores, lower minimum oxygen saturation, higher urea nitrogen, and higher heart rate also contributed toward higher predicted risk. Variable importance rankings were similar between databases (Spearman correlation 0.98).

**Figure 5.**
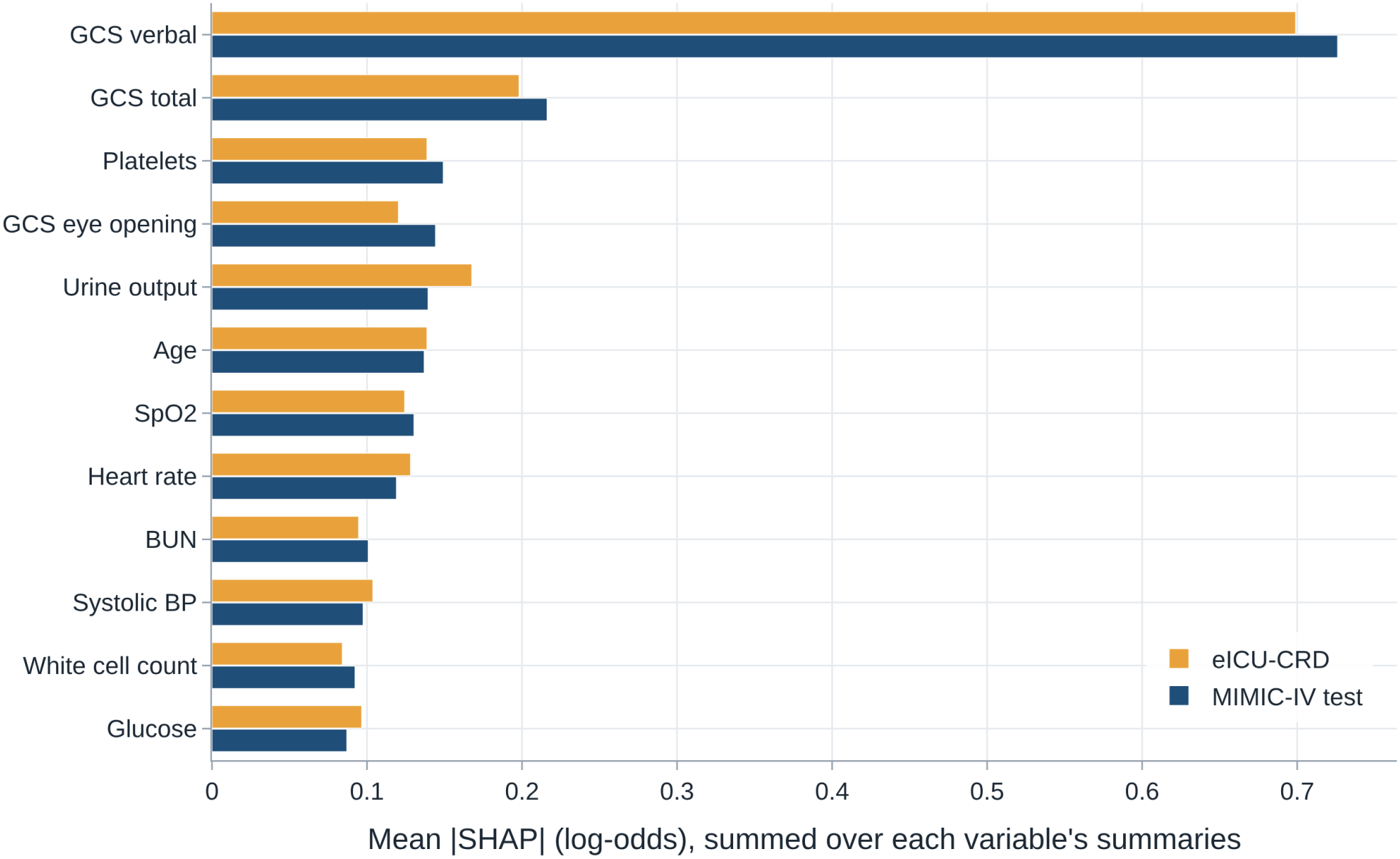
Mean absolute SHAP value for the 12 most important variables (summed over each variable’s summary statistics), MIMIC-IV test set and eICU-CRD.

**Figure 6.**
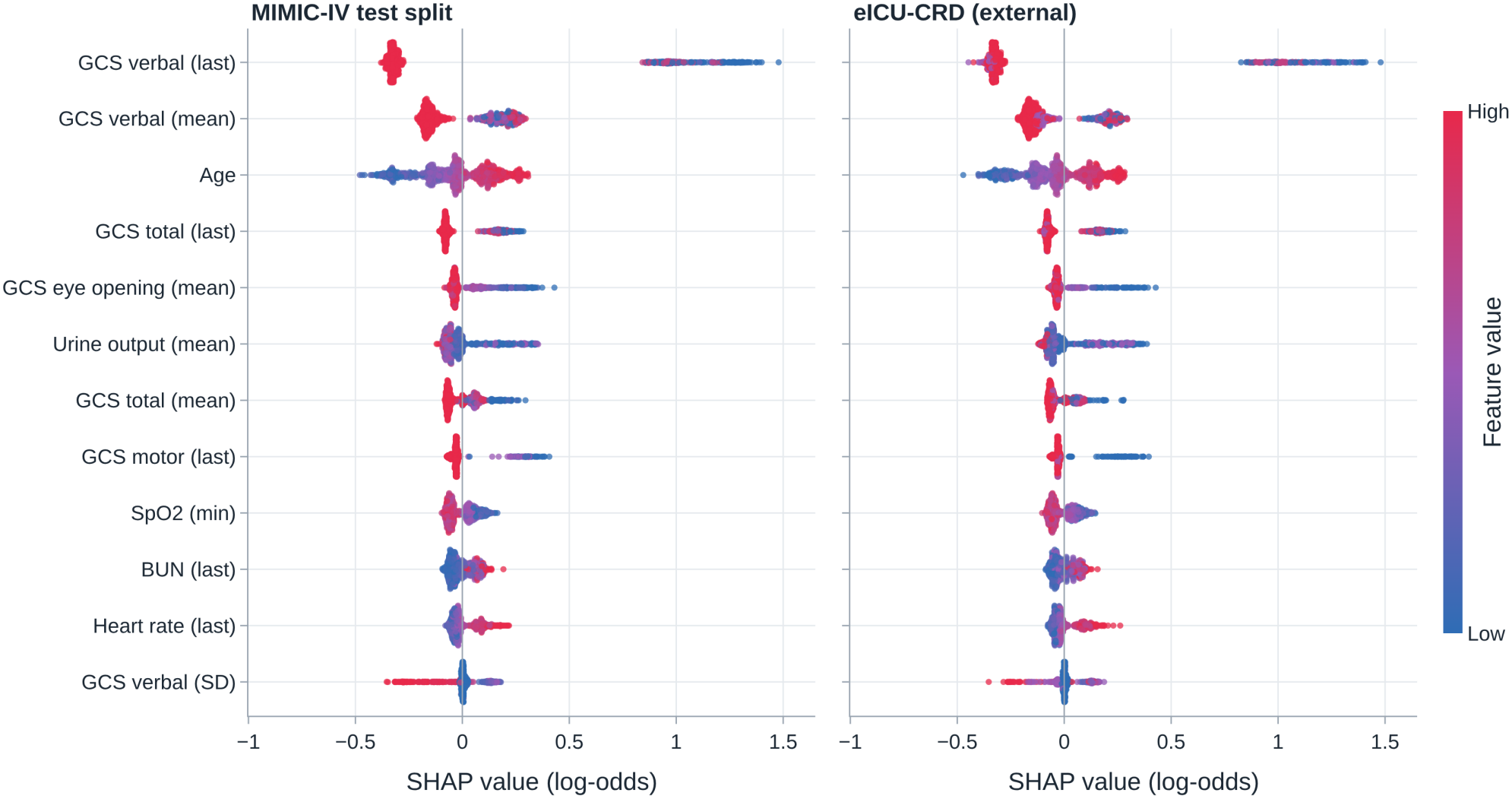
SHAP values (log-odds scale) of the 12 most important features of the primary gradient boosting model in the MIMIC-IV test split (left) and eICU-CRD (right). Colour shows the feature value (blue low, red high). Values were estimated with a permutation explainer.

Excluding all four GCS variables yielded AUROCs of 0.781 internally and 0.683 externally. Excluding verbal GCS alone yielded an external AUROC of 0.741. Using only last and mean values reduced the feature count from 110 to 42 and yielded an external AUROC of 0.738. Adding RASS yielded an external AUROC of 0.766 (95% CI 0.749-0.783; Table 5). A gradient boosting baseline using age and the last GCS components had AUROCs of 0.820 internally and 0.712 externally. The logistic regression baseline used the same five predictors and had an external AUROC of 0.709. In paired bootstrap comparisons with this logistic regression baseline, the full model had an AUROC difference of 0.036 externally (95% CI 0.021-0.049; hospital-clustered bootstrap 95% CI 0.019-0.056) and 0.032 internally (95% CI 0.021-0.042).

**Table 5.** Feature-set sensitivity analyses (gradient boosting, same split and recipe; eICU-CRD frozen).

| **Feature set** | **Features** | **Internal AUROC (95% CI)** | **External AUROC (95% CI)** |
|---|---|---|---|
| Primary | 110 | 0.848 (0.834-0.864) | 0.744 (0.724-0.764) |
| No GCS variables | 86 | 0.781 (0.763-0.799) | 0.683 (0.664-0.703) |
| No GCS verbal | 104 | 0.843 (0.827-0.860) | 0.741 (0.722-0.760) |
| Last and mean values only | 42 | 0.843 (0.828-0.860) | 0.738 (0.720-0.757) |
| Minimal baseline: age and last GCS components | 5 | 0.820 (0.801-0.838) | 0.712 (0.692-0.732) |
| Primary plus RASS | 116 | 0.854 (0.839-0.870) | 0.766 (0.749-0.783) |

RASS: Richmond Agitation-Sedation Scale. RASS is recorded alongside CAM-ICU assessments and was included only in sensitivity analyses.

### Sensitivity and Subgroup Analyses

External discrimination varied little across the four prediction-time and horizon combinations, with AUROCs ranging from 0.744 to 0.761 (Table S1 in Multimedia Appendix 1). Counting stays without a CAM-ICU assessment during the prediction horizon as negative reduced recorded delirium prevalence to 5.4% in MIMIC-IV and 5.1% in eICU-CRD. In this analysis, external AUROC was 0.718, compared with 0.731 in the assessed subset using the same model. The eICU-CRD analysis excluded stays with no CAM-ICU assessment recorded at any time.

Among stays lasting at least 48 hours, external AUROC was 0.724. External AUROC was 0.799 among stays with one CAM-ICU assessment during the prediction horizon and 0.719 among those with multiple assessments. Similar differences were observed in MIMIC-IV (Table S2 in Multimedia Appendix 1). External AUROC decreased with age, from 0.77 in patients younger than 65 years to 0.70 in those aged 80 years or older. It was also lower among ventilated patients than among nonventilated patients (0.67 vs 0.75); this difference was not observed in MIMIC-IV. Differences by sex and prior sedative exposure were small. Performance was similar across prediction windows but varied with age, ventilation status, and CAM-ICU assessment patterns.

### Exploratory Findings

#### Alert Performance and Hospital Variation

The alert analysis examined the proportion of ICU stays flagged for review and the proportion of subsequent documented delirium events identified. At a 10% alert rate in eICU-CRD, the model identified 35% of delirium events, with a positive predictive value of 25%. The median interval from prediction to the first documented positive CAM-ICU result among identified delirium events was 10.5 hours (Table S1 in Multimedia Appendix 2). The frozen threshold targeting 80% sensitivity in MIMIC-IV yielded 56% sensitivity in eICU-CRD and flagged 20.4% of stays. Across the 13 hospitals with at least 20 delirium events, the frozen policy produced alert rates of 4.9%-14.5% and sensitivities of 12%-40% (Figure S1 in Multimedia Appendix 2). At an equal 10% alert rate across eICU-CRD, sensitivity was 34.7% for the full model and 31.8% for the age and GCS baseline, a difference of 2.9 percentage points (95% CI 0.3-5.7). Alert workload and delirium event detection varied across hospitals, with a small sensitivity gain over the age-and-GCS baseline at equal workload.

#### Delirium Assessment Practice and Database Differences

CAM-ICU assessment coverage and data recording patterns differed between databases, while assessment coverage also varied across eICU-CRD hospitals. Coverage ranged from 2% to 83% across eICU-CRD hospitals (Figure S2 in Multimedia Appendix 2). When all eligible stays were included, coverage was not clearly associated with observed delirium prevalence, calibration, or discrimination. Assessment-probability weighting changed discrimination little, while discrimination was lower among sedated patients and those with verbal GCS of 1 (Table S2 in Multimedia Appendix 2). Recording differences contributed to database separability. Standardizing measurement precision changed the prediction model’s external AUROC only from 0.744 to 0.747. Weighting for assessment differences and standardizing measurement precision had little effect on external discrimination.

#### Hospital Calibration and Local Adaptation

Hierarchical analysis across all 44 hospitals confirmed variation in calibration, with average overestimation of delirium risk. Local intercept updating reduced median absolute calibration-in-the-large error from approximately 0.54 for the frozen model to 0.36 with 25 local stays and 0.26-0.31 with 100-200 stays. Updating both intercept and slope with 100-200 stays reduced high-risk alert-zone error from 0.22 to 0.12-0.13 (Table S3 in Multimedia Appendix 2; Figure S3 in Multimedia Appendix 2). Borrowing an adjustment from other hospitals provided little additional improvement. However, local intercept updating worsened calibration-in-the-large error in 39% of samples with 25 stays and 20% with 200 stays, despite the median improvements. Local updating improved calibration on average, but benefits were not consistent across samples.

## Discussion

### Principal Findings

This retrospective study developed and externally validated models for a first documented positive CAM-ICU result during the 24 hours after ICU hour 24. Three models were developed using MIMIC-IV and evaluated without updating in eICU-CRD. Gradient boosting achieved an internal AUROC of 0.85 and an external AUROC of 0.74. The LSTM had similar discrimination, while logistic regression had a lower external AUROC. Predicted risks were higher than observed delirium rates, and discrimination, calibration, and alert performance varied between hospitals. GCS measures contributed strongly to prediction, and an age-and-GCS baseline retained much of the full model’s discrimination. The study adds a hospital-level perspective to external validation by examining the reliability of predicted risks and alert policies alongside overall discrimination. Exploratory analyses showed uneven CAM-ICU assessment coverage and variable responses to local updating. Local updating generally improved calibration, but some updates performed worse than the frozen model. The model retained predictive ability externally, but its risk estimates and alerts performed differently across hospitals.

### Comparison With Prior Work

Li et al reported external AUROCs of 0.737-0.777 for postoperative delirium prediction in older ICU patients [14]. Their cohort included patients with a positive assessment on the first day, and that assessment result was used as a predictor. The present study excluded stays with a documented positive CAM-ICU result before ICU hour 24. DeLLiriuM reported an AUROC of 0.824 across combined MIMIC-IV and eICU-CRD external data [15]. Differences in population, predictors, outcome definitions, and the handling of unassessed stays limit direct comparisons. PRE-DELIRIC also used a different predictor set and was not evaluated in the present cohorts [8]. A multinational PRE-DELIRIC study evaluated recalibration across ICU populations, providing a published example of updating an existing delirium model for different settings [37]. Published guidance emphasizes evaluating prediction models in independent settings and assessing calibration alongside discrimination [16,17]. Beyond evaluating predictive accuracy, this study examined model generalisability across hospitals and whether limited local data could support adaptation for potential clinical use.

### Interpretation

External discrimination changed little across prediction times and horizons, but differed by assessment frequency, age, and ventilation status. Similar variable importance rankings in the two databases suggest that the same predictors contributed to risk estimates, although their relationship with delirium risk may have differed. Differences in patient characteristics, recording practices, and outcome assessment may contribute to the performance gap. Harmonizing measurement precision had little effect on external AUROC, so the recording differences examined did not explain the gap. Exploratory analyses examined assessment practices, recording differences, and cohort selection. However, the databases differed in several ways at the same time, so the analyses could not separate how much each factor contributed to the performance difference.

The importance of GCS suggests that the model partly captures neurological status before a documented positive CAM-ICU result. This association does not establish a distinct signal of delirium onset or a causal relationship. CAM-ICU findings may also change after sedative interruption, as shown in a prospective ICU study [38]. Assessment coverage was not clearly associated with hospital-level prevalence, calibration, or discrimination, but that finding does not exclude selection related to assessment at the patient level. Both observations support interpreting the model as predicting documented CAM-ICU positivity among assessed patients. Its added clinical value over an age-and-GCS baseline remains to be established.

### Implications for Deployment

The variation in calibration and frozen-policy alert performance supports evaluating predicted risks and alert thresholds in each intended hospital [17]. Local evaluation would need to consider how many patients are flagged, how many documented delirium events are identified, and whether that workload is feasible. A comparison with the age-and-GCS baseline at the same workload would help assess the practical value of the additional predictors. The retrospective decision curve analysis provides evidence about potential net benefit under the evaluated thresholds, but does not demonstrate improved patient outcomes.

Local updating offers a possible way to improve calibration, but its reliability depends on the available local data. In the exploratory comparisons, samples of 100-200 stays reduced median calibration error, and intercept-and-slope updating reduced error in the high-risk alert group. Some updates still increased error, and borrowing an adjustment from other hospitals provided little additional improvement. These findings support testing updates on separate local data and examining the available delirium event counts, rather than treating the sample sizes evaluated here as a general requirement for clinical use.

### Strengths and Limitations

The study used common predictor definitions and an explicit availability rule across two independent databases. The primary external validation evaluated frozen models, while analyses using external outcomes for updating were reported separately. Evaluation included discrimination, calibration, hospital-level variation, and comparison with an age-and-GCS baseline. The exploratory analyses added information about alert workload, assessment practices, and the stability of local adaptation.

First, the study was retrospective, and prospective evaluation is needed to establish its clinical usefulness. Second, the primary analysis included only stays with a valid CAM-ICU assessment during the prediction horizon. Never-assessed eICU-CRD stays were unavailable for patient-level analysis, and weighting could address only differences captured by recorded predictors. The findings may therefore not apply to patients without an assessment. Third, the outcome was a documented positive CAM-ICU result. Assessment timing, sedation, and discharge or death could affect its recording, so the interval to a positive result does not establish delirium onset or clinical warning time. The model produced one prediction at ICU hour 24; continuous monitoring was not evaluated. Fourth, both databases were from the United States and covered different periods, limiting generalisability to other populations and current practice. Fifth, using shared predictors required simplified medication and ventilation records and excluded some variables and comorbidities. Hyperparameter search was limited, and eICU-CRD bootstrap resampling did not account for repeated stays from the same patient. Sixth, individual hospital discrimination was evaluated in 13 of 44 hospitals with at least 20 delirium events, and estimates were imprecise [39]. The analysis across all 44 hospitals addressed calibration rather than discrimination. Finally, the exploratory analyses were added after the primary results were known, and the local adaptation findings require independent confirmation.

### Future Work

Further validation in an independent database and prospective evaluation would help establish whether the model remains reliable in other settings. Consistent CAM-ICU assessment would allow closer examination of how assessment timing and coverage affect the outcome and the population represented. Prospective comparisons could evaluate the full model and the age-and-GCS baseline at equal workload, alongside the stability of local updating and the effect on clinical decisions. Repeated prediction would require a separate design with defined outcomes and alert policies.

## Conclusions

A fixed-time ICU delirium prediction model retained predictive ability in external validation, although discrimination, calibration, and alert performance varied across hospitals. Exploratory updating using local data improved risk estimates on average, but the benefits were inconsistent. Hospitals should test the model’s performance and adjust its risk estimates as needed before practical use. These findings apply to patients with a recorded CAM-ICU assessment during the prediction window. Prospective evaluation is needed to establish clinical usefulness.

## Supporting information

Supplementary File 1: Sensitivity Analyses

Supplementary File 2: Exploratory Analyses, Tables, and Figures

## Data Availability

The data used in this study are available through PhysioNet: MIMIC-IV version 3.1 (https://physionet.org/content/mimiciv/3.1/) and eICU-CRD version 2.0 (https://physionet.org/content/eicu-crd/2.0/). Access requires registration, credentialing, completion of the required training, and acceptance of the applicable data-use agreements. Patient-level data cannot be redistributed by the authors. Aggregate results are provided in the manuscript and supplementary materials.

https://physionet.org/content/eicu-crd/2.0/

## Acknowledgments

The authors’ colleagues and reviewers are thanked for constructive comments. The RMIT RACE Hub is acknowledged for providing cloud infrastructure support. Generative artificial intelligence tools (Claude, Anthropic; ChatGPT, OpenAI) were used to assist with language editing, document formatting, and code preparation. All content was reviewed and verified by the authors, who take full responsibility for the content and accuracy of the manuscript.

## Data Availability

MIMIC-IV and eICU-CRD are available to credentialed users through PhysioNet [24,25]. The analysis code and the derived cohort definitions are available at https://github.com/SANTHAKUMAR09/delirium-hsp-transportability (code only; no patient-level data are shared).

## Authors’ Contributions

Santhakumar Ramamoorthy: conceptualization, methodology, software, formal analysis, investigation, data curation, visualization, writing (original draft), writing (review and editing). Priya Rani: supervision, conceptualization, funding acquisition, writing (review and editing). Glenn Matthews: supervision, resources, writing (review and editing). Shaun L Cloherty: supervision, resources, funding acquisition, writing (review and editing). Mahdi Babaei: supervision, resources, writing (review and editing). James Mahon: supervision, funding acquisition, resources, writing (review and editing). Richard Kane: funding acquisition, resources, writing (review and editing). Christine Untario: funding acquisition, resources, writing (review and editing). David A Scott: resources, writing (review and editing). Lis Evered: resources, writing (review and editing).

## Abbreviations

AUPRC: area under the precision-recall curve
AUROC: area under the receiver operating characteristic curve
CAM-ICU: Confusion Assessment Method for the Intensive Care Unit
ECE: expected calibration error
EHR: electronic health record
GCS: Glasgow Coma Scale
ICU: intensive care unit
PPV: positive predictive value
RASS: Richmond Agitation-Sedation Scale
SHAP: Shapley additive explanations
TRIPOD+AI: Transparent Reporting of a Multivariable Prediction Model for Individual Prognosis or Diagnosis, extended for artificial intelligence.

## Multimedia Appendix 1

Additional sensitivity analyses.

## Multimedia Appendix 2

Additional exploratory tables and figures.

