## Supplementary File 1: Sensitivity Analyses for "Hospital-Level Generalisability of ICU Delirium Prediction: Retrospective External Validation Study"

### Additional exploratory tables and figures

Supporting displays for the exploratory analyses described in the main manuscript. Essential methods notes accompany the relevant tables. These analyses were added after the primary results were known.

Table S1. Alert workload and time to the first documented positive CAM-ICU at fixed alert rates (gradient boosting, uncalibrated ranking). Top-percentage rows are workload-matched retrospective rankings within each database.

| Setting | Operating point | Alerts, % | Sensitivity | PPV | Alerts per delirium event found | Median time to first positive CAM-ICU, h |
| --- | --- | --- | --- | --- | --- | --- |
| MIMIC-IV test | Top 5% | 5.0 | 27% | 55% | 1.8 | 9.7 |
| eICU-CRD | Top 5% | 5.0 | 19% | 27% | 3.7 | 12.1 |
| MIMIC-IV test | Top 10% | 10.0 | 43% | 44% | 2.2 | 9.6 |
| eICU-CRD | Top 10% | 10.0 | 35% | 25% | 4.1 | 10.5 |
| MIMIC-IV test | Top 20% | 20.0 | 69% | 36% | 2.8 | 9.5 |
| eICU-CRD | Top 20% | 20.0 | 56% | 20% | 5.1 | 10.4 |

PPV: positive predictive value. The time to first positive CAM-ICU is the interval from the prediction time to the first documented positive CAM-ICU among detected delirium events. It is not the time to biological onset and should not be read as warning time.

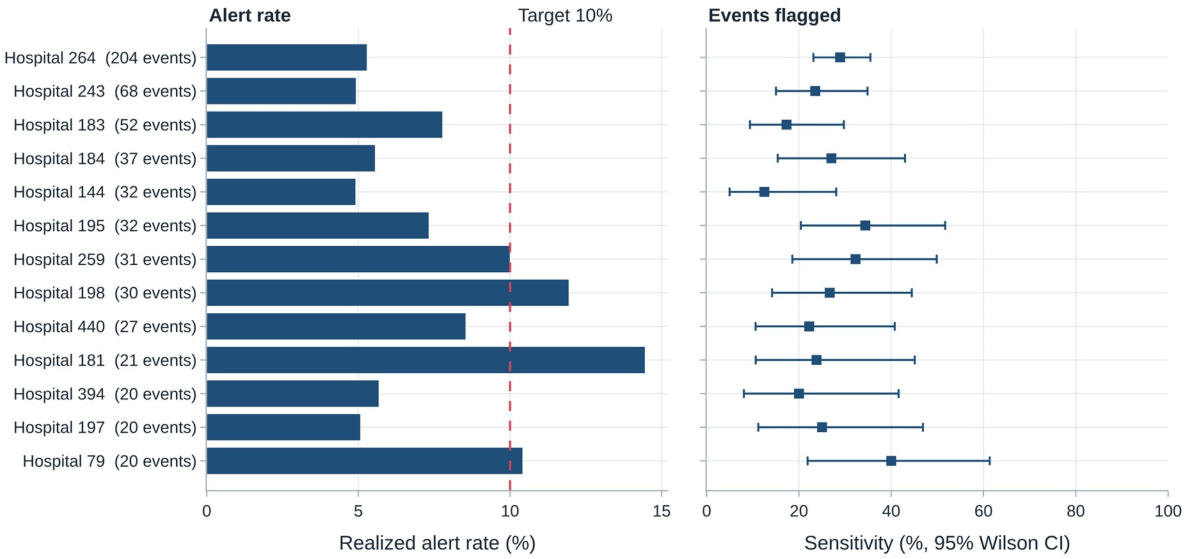


Figure S1. Realized alert rate (left) and sensitivity (right) in each eICU-CRD hospital with at least 20 delirium events when one frozen cutoff, set to alert 10% of patients in MIMIC-IV, is applied (95% Wilson CI). Dashed line: 10% target.

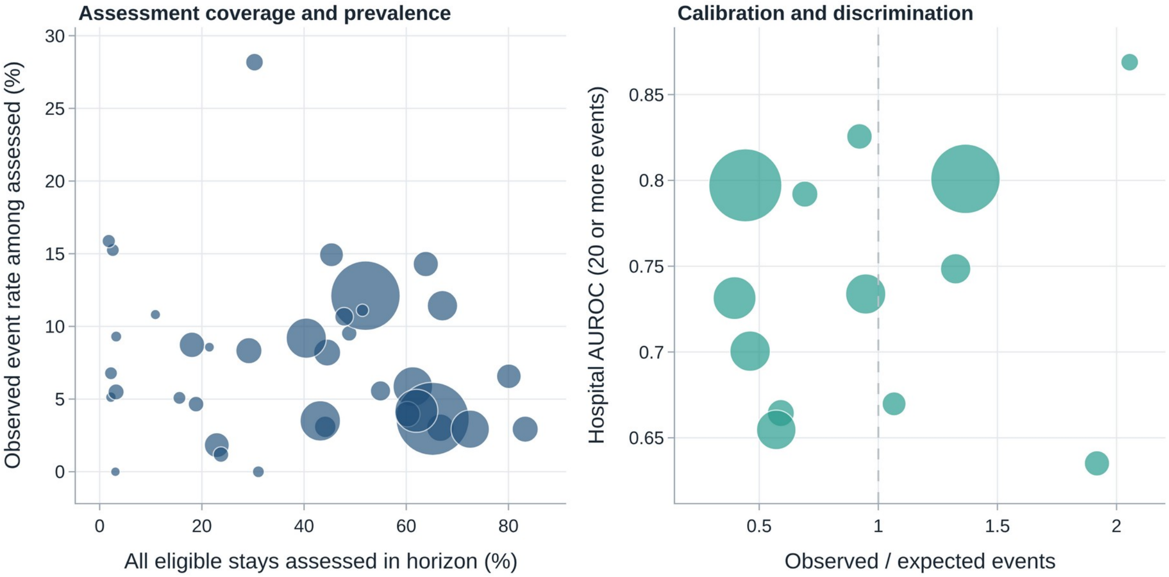


Figure S2. Hospital-level assessment practice and outcomes in eICU-CRD. Left: assessed share (share of all eligible stays assessed in the horizon, including never-assessed stays) vs observed delirium event rate among the assessed (point size scales with assessed stays). Right: observed/expected delirium events vs hospital AUROC (hospitals with at least 20 delirium events).

Table S2. Inverse-probability-of-assessment weighting and discrimination by pre-prediction arousal, ventilation, and verbal GCS strata (primary gradient boosting model, not refitted).

| Analysis / stratum | Database | Stays | Delirium events (observed; weighted total for weighted rows) | AUROC (95% CI) | Observed / expected |
|---|---|---|---|---|---|
| Unweighted | MIMIC-IV test | 6,308 | 650 | 0.848 (0.834–0.864) | 0.92 |
| Inverse-probability weighted (weighted delirium event total) | MIMIC-IV test | 6,308 | 740 | 0.859 (0.842–0.875) | 0.93 |
| Unweighted | eICU-CRD | 10,495 | 746 | 0.744 (0.724–0.764) | 0.75 |
| Inverse-probability weighted (weighted delirium event total) | eICU-CRD | 10,495 | 794 | 0.750 (0.732–0.770) | 0.74 |
| last RASS recorded and ≥ −1 | MIMIC-IV test | 5,659 | 394 | 0.812 (0.791–0.832) | 0.88 |
| last RASS −2 to −3 | MIMIC-IV test | 395 | 141 | 0.674 (0.621–0.723) | 0.98 |
| last RASS ≤ −4 | MIMIC-IV test | 221 | 110 | 0.673 (0.597–0.742) | 1.01 |

| Analysis / stratum | Database | Stays | Delirium events (observed; weighted total for weighted rows) | AUROC (95% CI) | Observed / expected |
|---|---|---|---|---|---|
| last RASS not recorded | MIMIC-IV test | 33 | 5 | not estimated (<10 delirium events) | NA |
| excluding last RASS ≤ −4 | MIMIC-IV test | 6,087 | 540 | 0.834 (0.817–0.850) | 0.91 |
| invasively ventilated in first 24 h | MIMIC-IV test | 1,763 | 364 | 0.820 (0.794–0.841) | 1.00 |
| not ventilated | MIMIC-IV test | 4,545 | 286 | 0.814 (0.793–0.844) | 0.84 |
| last verbal GCS = 1 | MIMIC-IV test | 1,023 | 357 | 0.694 (0.665–0.728) | 0.95 |
| last verbal GCS > 1 | MIMIC-IV test | 5,282 | 293 | 0.789 (0.764–0.816) | 0.90 |
| last verbal GCS not recorded | MIMIC-IV test | 3 | 0 | not estimated | NA |
| last RASS recorded and ≥ −1 | eICU-CRD | 8,370 | 493 | 0.739 (0.714–0.762) | 0.78 |
| last RASS −2 to −3 | eICU-CRD | 642 | 117 | 0.547 (0.497–0.607) | 0.64 |
| last RASS ≤ −4 | eICU-CRD | 182 | 61 | 0.564 (0.493–0.645) | 0.73 |
| last RASS not recorded | eICU-CRD | 1,301 | 75 | 0.721 (0.646–0.792) | 0.79 |
| excluding last RASS ≤ −4 | eICU-CRD | 10,313 | 685 | 0.735 (0.714–0.754) | 0.75 |
| invasively ventilated in first 24 h | eICU-CRD | 2,241 | 275 | 0.671 (0.631–0.704) | 0.67 |
| not ventilated | eICU-CRD | 8,254 | 471 | 0.752 (0.728–0.774) | 0.81 |
| last verbal GCS = 1 | eICU-CRD | 840 | 193 | 0.589 (0.545–0.625) | 0.57 |
| last verbal GCS > 1 | eICU-CRD | 8,687 | 478 | 0.730 (0.702–0.754) | 0.77 |
| last verbal GCS not recorded | eICU-CRD | 968 | 75 | not estimated | NA |

For weighted rows, the delirium events column is the weighted delirium event total (inverse-probability weights applied to observed delirium events, rounded), not an observed count. The RASS strata (recorded ≥ −1, −2 to −3, ≤ −4, not recorded) and the verbal GCS strata (=1, >1, not recorded) each add up to the full cohort of that database; the rows 'excluding last RASS ≤ −4' and the ventilation rows overlap with them. RASS: Richmond Agitation-Sedation Scale; NA: not applicable. Assessment probabilities were estimated with cross-fitted gradient boosting, using patient-grouped folds in MIMIC-IV and hospital-grouped folds in eICU-CRD. Inverse-probability weights were trimmed at the 1st and 99th percentiles. Weighting assumes that assessment is independent of outcome after accounting for measured pre-prediction predictors. Never-assessed eICU-CRD stays were unavailable for patient-level analysis.

Table S3. Local adaptation with limited labelled data: median over the 8 hospitals with enough stays for every sample size (200 random adaptation samples per hospital and size; test stays disjoint from the adaptation sample).

| Update method | \|CIL\| n=25 | \|CIL\| n=50 | \|CIL\| n=100 | \|CIL\| n=200 | Alert-zone error n=25 | Alert-zone error n=50 | Alert-zone error n=100 | Alert-zone error n=200 |
|---|---|---|---|---|---|---|---|---|
| Frozen model | 0.54 | 0.54 | 0.55 | 0.64 | 0.22 | 0.22 | 0.22 | 0.22 |

| Update method | \|CIL\| n=25 | \|CIL\| n=50 | \|CIL\| n=100 | \|CIL\| n=200 | Alert-zone error n=25 | Alert-zone error n=50 | Alert-zone error n=100 | Alert-zone error n=200 |
| --- | --- | --- | --- | --- | --- | --- | --- | --- |
| Borrowed shift (no local data) | 0.54 | 0.53 | 0.52 | 0.54 | 0.20 | 0.20 | 0.20 | 0.20 |
| Local intercept | 0.36 | 0.31 | 0.31 | 0.26 | 0.17 | 0.16 | 0.15 | 0.15 |
| Local intercept and slope | 0.40 | 0.34 | 0.33 | 0.26 | 0.17 | 0.15 | 0.13 | 0.12 |
| Borrowed prior plus local intercept | 0.42 | 0.33 | 0.28 | 0.26 | 0.16 | 0.16 | 0.16 | 0.16 |

|CIL|: absolute calibration-in-the-large error, |log(observed/expected)|; alert-zone error: absolute difference between observed rate and mean predicted risk among stays with updated risk of at least 20%. Lower is better for both. Test sets shrink as the adaptation sample grows, so the frozen model's error also changes across columns; methods should be compared within each sample-size column, not across columns. Local updates used penalized maximum likelihood with Gaussian priors: intercept mean 0 and standard deviation 1; slope mean 1 and standard deviation 0.5. The borrowed shift was estimated from all other hospitals, excluding the target hospital, with prior standard deviation 10. Local intercept updating with a borrowed prior used the borrowed shift as the prior mean and standard deviation 0.5. Penalization retained samples with no delirium events.

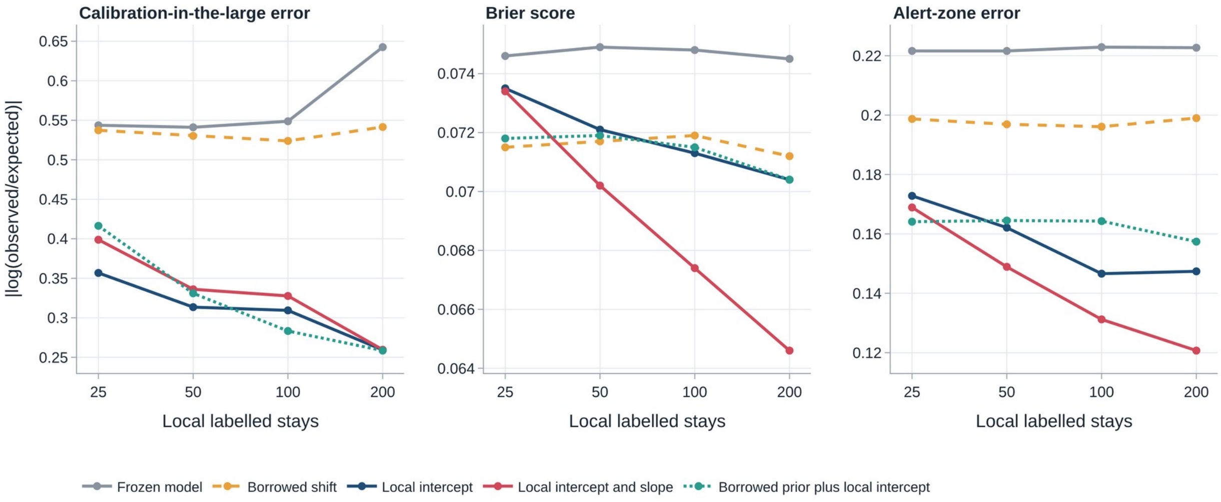


Figure S3. Effect of local updating on calibration-in-the-large error, Brier score, and alert-zone calibration error as a function of the number of locally labelled stays (median over the 8 hospitals present at every sample size).

### Abbreviations

AUROC: area under the receiver operating characteristic curve; CAM-ICU: Confusion Assessment Method for the Intensive Care Unit; CI: confidence interval; CIL: calibration-in-the-large; eICU-CRD: eICU Collaborative Research Database; GCS: Glasgow Coma Scale; ICU: intensive care unit; MIMIC-IV: Medical Information Mart for Intensive Care IV; PPV: positive predictive value; RASS: Richmond Agitation-Sedation Scale.
