## Supplementary File 2: Exploratory Analyses, Tables, and Figures for "Hospital-Level Generalisability of ICU Delirium Prediction: Retrospective External Validation Study"

### Additional sensitivity analyses

Supporting results for the gradient boosting model developed using MIMIC-IV and evaluated in eICU-CRD. Frozen evaluation applied the model without refitting or recalibration. AUROC denotes area under the receiver operating characteristic curve; CI denotes confidence interval; CAM-ICU denotes Confusion Assessment Method for the Intensive Care Unit; GCS denotes Glasgow Coma Scale; SHAP denotes Shapley additive explanations.

#### Prediction time and horizon

Table S1. Gradient boosting across prediction time and horizon configurations (eICU-CRD frozen).

| Configuration | eICU stays / delirium events | Internal AUROC | External AUROC (95% CI) | External slope | Hospital-stratified AUROC (hospitals) | Leave-one-hospital-out refit AUROC |
| --- | --- | --- | --- | --- | --- | --- |
| Hour 24, 24 h horizon (primary) | 10,495 / 746 | 0.848 | 0.744 (0.724–0.764) | 0.64 | 0.744 (13) | 0.761 |
| Hour 24, 48 h horizon | 11,354 / 1,160 | 0.835 | 0.751 (0.734–0.768) | 0.67 | 0.755 (15) | 0.763 |
| Hour 48, 24 h horizon | 5,762 / 409 | 0.839 | 0.761 (0.738–0.786) | 0.61 | 0.751 (4) | 0.777 |
| Hour 48, 48 h horizon | 6,247 / 631 | 0.859 | 0.754 (0.735–0.774) | 0.65 | 0.769 (11) | 0.777 |

Hospital-stratified AUROC is the random-effects pooled estimate of the frozen model over hospitals with at least 20 delirium events (number in parentheses; only 4 hospitals qualify for the hour 48/24 h configuration).

External AUROC ranged from 0.744 to 0.761 across the four configurations. The primary configuration was prediction at ICU hour 24 with a 24-hour horizon; it was not selected by comparing performance across configurations.

### Assessment conditioning

Table S2. Performance of the primary gradient boosting model in subsets defined by outcome observability.

| Subset | Database | Stays | Delirium events | AUROC (95% CI) | Observed / expected |
| --- | --- | --- | --- | --- | --- |
| all assessed (primary) | MIMIC-IV test | 6,308 | 650 | 0.848 (0.834–0.864) | 0.92 |
| ICU stay >= 48 h (in ICU for the whole horizon) | MIMIC-IV test | 4,539 | 607 | 0.827 (0.809–0.844) | 1.01 |
| exactly 1 assessment in horizon | MIMIC-IV test | 2,644 | 226 | 0.872 (0.849–0.893) | 0.72 |
| >=2 assessments in horizon | MIMIC-IV test | 3,664 | 424 | 0.836 (0.817–0.857) | 1.08 |
| all assessed (primary) | eICU-CRD | 10,495 | 746 | 0.744 (0.724–0.764) | 0.75 |
| ICU stay >= 48 h (in ICU for the whole horizon) | eICU-CRD | 7,031 | 624 | 0.724 (0.702–0.746) | 0.79 |
| exactly 1 assessment in horizon | eICU-CRD | 3,319 | 229 | 0.799 (0.771–0.827) | 0.67 |
| >=2 assessments in horizon | eICU-CRD | 7,176 | 517 | 0.719 (0.694–0.744) | 0.79 |

The model was not refitted. Observed/expected is the observed delirium event rate divided by the mean predicted risk. Confidence intervals for the primary cohort are those reported in the main manuscript; other subsets were bootstrapped separately.

Counting stays without an assessment during the prediction horizon as negative reduced recorded delirium prevalence to 5.4% in the MIMIC-IV test split and 5.1% in eICU-CRD. In this analysis, external AUROC was 0.718 (95% CI 0.698–0.735), compared with 0.731 (95% CI 0.711–0.750) in the assessed subset using the same model. Never-assessed eICU-CRD stays were unavailable for patient-level analysis.
